# Testing the explainers: simulation-validated attribution maps of brain age in normal aging and Alzheimer’s disease

**DOI:** 10.64898/2026.12.22.26371258

**Authors:** Hoang Nam Le, Saba Ishrat, Ram Sapkota, Bahram Yaghooti, Taslim Murad, Deepa S. Thakuri, Ganesh B. Chand, Alzheimer’s Disease Neuroimaging Initiative

## Abstract

Brain age derived from structural MRI is a candidate biomarker of brain aging and neurodegeneration in mild cognitive impairment (MCI) and Alzheimer’s disease (AD). However, the features driving deep learning predictions remain opaque, and explainable artificial intelligence (XAI) maps of these models are rarely validated. We trained a 3D EfficientNet-B1 on voxel-wise volumetric maps from 1,753 participants (1,078 cognitively normal [CN], 632 MCI/AD and 43 other diagnoses) with five-fold cross-validation (mean absolute error, 4.02 years; *r* = 0.784); the bias-corrected brain age gap increased with clinical stage (AD versus CN, +3.3 years). Seven XAI methods were tested on semi-synthetic data in which tissue was removed from whole brain regions of increasing extent (three patterns) or from 1–5 mm boxes within those regions (three patterns), scored with a rank-based metric against model-free null maps, and checked by model randomization. On the region patterns, the gradient map showed the largest model-dependent drop in ground-truth attribution (0.25–0.38, above its edge-based null), whereas the sensitivity of Integrated Gradients and DeepLIFT was largely explained by input intensity and their maps kept about half of their structure after all weights were re-initialized; KernelSHAP was not reproducible, and no method resolved 1 mm structure. The gradient map was therefore used to compare CN and MCI/AD participants at every brain voxel, adjusted for age, sex and cohort. CN participants showed higher attribution in the caudate, fornix, cingulate and medial frontal regions, and MCI/AD participants in the temporal pole, entorhinal cortex and inferior temporal gyrus; effects were small (|*d*| ≤ 0.39) and present within each cohort. Among patients, lower attribution in the caudate, fornix and periventricular regions accompanied worse Clinical Dementia Rating Sum of Boxes, an association explained by diagnostic stage. With a simulation-validated map, an age-trained model showed distinct voxel-level attribution patterns across clinical groups without disease labels.

## 1 INTRODUCTION

The concept of brain age, an estimate of the biological age of the brain derived from structural magnetic resonance imaging (MRI) in a data-driven fashion, has attracted substantial interest as a surrogate biomarker of neurodegeneration. The difference between predicted brain age and chronological age, often termed the brain age gap (BAG), has been associated with cognitive decline, dementia progression, and mortality risk.^1–3^ In the context of mild cognitive impairment (MCI) and Alzheimer’s disease (AD), greater brain age relative to chronological age, reflected by positive BAG, has been reported consistently across independent cohorts, suggesting that the brain age framework may capture disease-related structural changes that precede clinical diagnosis.^4^

Deep learning has rapidly become the dominant approach for brain age prediction from volumetric neuroimaging data. Three-dimensional convolutional neural networks (3D CNNs) trained on voxel-wise input can model complex, spatially distributed patterns of brain structure, achieving substantially lower prediction errors than classical machine learning approaches.^5,6^ However, the same representational power that confers predictive accuracy also renders these models difficult to interpret. The internal computations of a deep neural network are distributed across millions of parameters, making it non-trivial to identify which brain structures the model relies upon, a limitation that is particularly consequential when predictions are intended to inform clinical understanding of disease.

Explainable artificial intelligence (XAI) methods address this gap by generating post-hoc attribution maps that assign a relevance score to each input feature, here, each voxel, with respect to a given prediction. Gradient-based methods such as Guided Backpropagation,^7^ Integrated Gradients,^8^ and DeepLIFT^9^ have been applied to neuroimaging models to produce spatial maps of model attention. XAI has been used to characterize which brain regions contribute to brain age predictions in healthy populations.^10^ Explanations of deep network behavior fall into several families that differ in what they take as the unit of explanation.^11,12^ These families answer materially different questions, and recent systematic reviews emphasize that none is universally preferable: the appropriate form depends on the downstream task and on who will consume the explanation.^13^

For volumetric neuroimaging, visual attribution occupies a privileged position among these options for three reasons. First, the input is intrinsically spatial: each voxel carries an anatomical address in a common template space, so an attribution map is directly interpretable as a statement about neuroanatomy rather than about abstract features.^14^ Second, the clinical reasoning such a model is intended to complement is itself spatial, radiological assessment of neurodegeneration proceeds by localizing atrophy, ventricular enlargement and white matter change to specific structures, so a spatially resolved explanation can be checked in the terms clinicians already use.^15^ Third, and central to the present work, spatial attribution maps can be compared with anatomical parcellations, while controlled perturbation experiments provide a means of quantitatively evaluating attribution performance against known ground truth.

XAI has also been applied to deep learning brain age models.^16^ Because real data offer no ground truth, the resulting maps are usually judged qualitatively, and few studies have evaluated them in a controlled setting with known ground truth. Moreover, a systematic comparison of attribution maps between cognitively normal (CN) individuals and MCI/AD patients has not been reported. If a brain age model trained solely on chronological age implicitly learns representations that differ systematically between CN and AD-affected brains, this may suggest that the structural features contributing to brain-age predictions also vary with clinical status, a hypothesis consistent with the “brain aging” framework of AD.^2^ Characterizing where these differences arise, at both regional and voxel-level resolution, would provide a data-driven, XAI-derived perspective on anatomical features contributing to brain-age predictions across clinical groups.

Structural changes associated with normal aging and AD affect partly overlapping brain regions, although their regional patterns and clinical significance differ. Longitudinal MRI studies have demonstrated widespread cortical changes during healthy aging, particularly in prefrontal and temporal regions,^17^ whereas AD is associated with a characteristic pattern of cortical thinning involving vulnerable limbic and association regions.^18^ Recent neuroimaging research has further highlighted the voxel-level anatomical heterogeneity of AD-related changes.^19^ Because brain age is a global estimate that does not reveal the regional features underlying individual predictions, these findings motivate examining whether a brain-age prediction model assigns different importance to anatomical voxel features across cognitively normal and clinically impaired participants.

In the present study, we used simulations to test the explanation methods before applying them to patients. We trained a 3D EfficientNet-B1 to predict age from voxel-wise volumetric maps of Regional Analysis of Volumes Examined in Normalized Space (RAVENS) from two cohorts, the Alzheimer’s Disease Neuroimaging Initiative (ADNI) and the Knight Alzheimer Disease Research Center (Knight ADRC). Because real scans offer no ground truth for what a model should attend to, we created one by removing tissue from known brain regions in otherwise normal scans and asked which of seven XAI methods found the change and whether their maps depended on what the model had learned. The study contributes (i) a semi-synthetic benchmark that tests attribution methods against known ground truth at the scale of regions and of individual voxels, with checkerboard patterns that establish the spatial resolution limit of each method; (ii) model-free null maps matched to the bias of each method; and (iii) a voxel-wise comparison of the validated gradient map between CN and MCI/AD participants, together with its association with dementia severity. We hypothesized that this comparison would reveal differences in the features contributing to brain-age predictions across clinical groups, despite the model being trained without diagnostic labels.

## 2 MATERIALS AND METHODS

### 2.1 Participants and datasets

Structural MRI data were obtained from two independent cohorts: ADNI and Washington University’s Knight ADRC. Participants were classified as CN (*n* = 1,078) or as patients, including those diagnosed with MCI or AD (PT; *n* = 632) based on clinical diagnosis at the time of imaging. The ADNI sample (*n* = 662) comprised CN (*n* = 182), early MCI (EMCI; *n* = 176), late MCI (LMCI; *n* = 157) participants; the Knight ADRC sample (*n* = 1,091) comprised CN (*n* = 896) and AD dementia (*n* = 152) participants and 43 participants with other clinical diagnoses (uncertain dementia, *n* = 39; “0.5 in memory only“, n = 2; non-AD dementia, *n* = 1; uncertain, possibly non-AD dementia, *n* = 1). These 43 subjects were excluded from all group comparisons, which therefore compare CN (*n* = 1,078) with PT (*n* = 632; EMCI, LMCI and AD). The combined sample used for the brain age model comprised *N* = 1,753 participants, with chronological ages ranging from 45 to 92 years. All MRI acquisitions were performed according to standardized protocols at each site, and only baseline scans were included.

Data used in the preparation of this article were obtained from the ADNI database (adni.loni.usc.edu). The ADNI was launched in 2003 as a public-private partnership, led by Principal Investigator Michael W. Weiner, MD. The primary goal of ADNI has been to test whether serial MRI, PET, other biological markers, and clinical and neuropsychological assessment can be combined to measure the progression of MCI and early AD. The Knight ADRC at Washington University in St. Louis maintains a longitudinal registry of community-dwelling volunteers spanning CN older adults, individuals with mild cognitive impairment, and patients with symptomatic AD dementia.

### 2.2 Image processing and feature extraction

Structural T1-weighted MRI scans were processed using a multi-atlas label propagation pipeline to generate RAVENS maps. RAVENS maps encode voxel-wise tissue density relative to a standard brain template, providing a spatially normalized representation of gray matter, white matter, and cerebrospinal fluid volumes at each voxel. The maps were registered to a common Montreal Neurological Institute (MNI) template, yielding volumetric arrays of shape 170 × 208 × 160 voxels. Prior to model training, each volume was normalized to zero mean and unit variance on a per-subject basis.

### 2.3 Brain age prediction model

We trained EfficientNet-B1,^20^ using five-fold cross-validation with participant-level splits (one scan per participant), to predict chronological age from RAVENS maps. For each fold, the model was trained to minimize the mean squared error using the AdamW optimizer (weight decay 1 × 10⁻⁵; batch size 6) with a OneCycleLR learning rate schedule (maximum learning rate 1 × 10⁻³; 30% warm-up followed by cosine annealing; at most 100 epochs), automatic mixed precision (AMP), and early stopping with a patience of 18 epochs based on validation mean absolute error (MAE). The final brain age estimate for each participant was the out-of-fold prediction from the fold in which that participant served as the held-out validation subject. Model performance was evaluated using MAE, root mean squared error (RMSE), Pearson correlation coefficient (*r*), and coefficient of determination (*R²*), computed across all out-of-fold predictions. Model architecture is given in **Supplementary Method B**.

The brain age gap was computed from the out-of-fold predictions as predicted minus chronological age. Since regression toward the mean makes the gap depend on age (overestimation in younger and underestimation in older participants), a linear model, *gap* = *a* + *b* × *age*, was fitted in CN participants and subtracted from every participant’s gap. The bias-corrected gap was compared across CN, EMCI, LMCI and AD participants by analysis of covariance adjusted for age, sex and cohort (overall group effect, *F* test), followed by each patient group versus CN with Holm correction; the same contrasts were fitted within each cohort.

All analyses were implemented in Python 3.12 using PyTorch 2.11,^21^ MONAI,^22^ nibabel, and scikit-learn.^23^

### 2.4 XAI attribution methods

Seven post-hoc XAI attribution methods were applied to the trained EfficientNet-B1 model to identify voxels contributing to the model’s brain age predictions: GradCAM, Guided GradCAM,^24^ Gradient,^25^ Integrated Gradients,^8,26^ DeepLIFT,^9^ Occlusion,^27^ and KernelSHAP.^28^ Implementations were done using Captum^29^ and applied, for each participant, to the checkpoint with lowest validation MAE of the fold in which that participant was held out, so that no participant was explained by a model trained on it.

For each subject in the validation set of each fold, the input volume was *z*-score normalized to zero mean and unit variance to match the training preprocessing, then passed through the frozen model. Each XAI method produced a voxel-level attribution map of the same spatial dimensions as the input. Gradient-based methods (GradCAM, Gradient, Guided GradCAM, Integrated Gradients, DeepLIFT) computed attribution with respect to the predicted brain age output. For GradCAM and Guided GradCAM, feature maps and gradients were extracted from the final mobile inverted bottleneck stage of the backbone (efficientnet._blocks.6; 320 channels), which precedes the 1 × 1 × 1 head convolution and global pooling; the resulting coarse activation map was trilinearly interpolated back to the full input resolution. Occlusion replaced a sliding 16 × 16 × 16-voxel window (stride 8 voxels) with the reference value and recorded the change in predicted age; KernelSHAP estimated Shapley values for non-overlapping 16 × 16 × 16-voxel supervoxels from 200 coalition samples.

Integrated Gradients (50 interpolation steps), DeepLIFT, Occlusion and KernelSHAP require a reference input. All four used an all-zero reference in the *z*-scored input space, which corresponds to a uniform volume at each participant’s mean intensity. The Gradient map, GradCAM and Guided GradCAM do not use a reference input. For all methods the absolute value of the attribution was taken and each participant’s map was min-max scaled to [0, 1] before group averaging.

### 2.5 Simulation validation of XAI methods

We adopted a semi-synthetic validation framework inspired by Hesse et al.,^30^ who showed that fully controllable synthetic datasets with known, semantically meaningful interventions provide a principled basis for quantitative XAI evaluation. Unlike their approach, which uses entirely synthetic imagery, we embed known signal perturbations into real brain volumes, preserving realistic tissue characteristics while retaining exact knowledge of the ground-truth signal location.

Two complementary simulation conditions were designed: the first tests whether XAI methods can recover the correct anatomical regions when signal is removed from an entire region of interest (ROI), while the second assesses whether XAI methods can resolve fine-grained spatial structure within a region.

#### 2.5.1 ROI-Level pattern recovery

Let Ω = {1, … , *H*} × {1, … , *W*} × {1, … , *D*} denote the voxel grid of a registered volume, with *H* × *W* × *D* = 170 × 208 × 159, and let *v* = (*i*, *j*, *k*) ∈ Ω index a single voxel. Each subject is represented by a RAVENS volume **x** ∈ ℝ*^H^*^×*W*×*D*^, where **x**(*v*) is the tissue density at voxel *v*. Let l: Ω → ℒ ∪ {0}, where ℒ is the set of MUSE (multi-atlas region segmentation utilizing ensembles of registration algorithms and parameters) region labels, |ℒ| = 145, and 0 denotes background, be the MUSE atlas labeling, assigning each voxel its anatomical region index, and let S denote the subset of region indices selected for a given experiment.

The ground-truth mask **m** ∈ {0,1}*^H^*^×*W*×*D*^ marks every voxel belonging to a selected region:

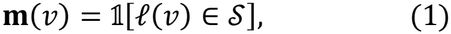

where 1[⋅] is the indicator function, equal to 1 when its argument is true and 0 otherwise.

Starting from the *N* = 1,078 cognitively normal subjects 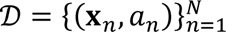, with *a_n_* the chronological age of subject *n*, the cohort was randomly partitioned into two disjoint halves ℐ_CN_ and ℐ_PT_ with |ℐ_PT_| = ⌊*N*/2⌋. Subjects assigned to ℐ_PT_ were converted to pseudo-patients by zeroing every ground-truth voxel:

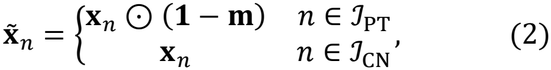

where ⊙ denotes the element-wise product and **1** is the all-ones tensor, so that **1** − **m** preserves voxels outside the mask and suppresses those inside it. Chronological age labels *a_n_* were left unchanged for all subjects, so the perturbation alters only the input distribution and not the regression target.

#### 2.5.2 Voxel-level pattern localization

To probe fine-grained localization, the ground-truth mask was restricted to a sparse checkerboard subset of the selected regions. Let *B* denote the edge length of each cubic box in voxels and *S* the gap between adjacent boxes, giving a lattice period *P* = *B* + *S*. Because the volumes are resampled to 1 mm isotropic resolution, *B* and *S* correspond directly to millimeters. The checkerboard occupancy field is separable across the three spatial axes:

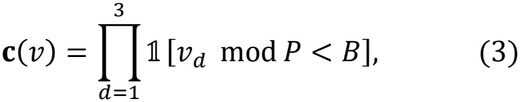

where *v_d_* is the coordinate of voxel *v* along axis *d*. A voxel is therefore active only when it falls inside the leading *B* positions of the period along all three axes, which yields isolated cubic boxes of side *B* separated by *S* voxels of empty space. The ground-truth mask is the intersection of this lattice with the anatomical mask in Equation (1):

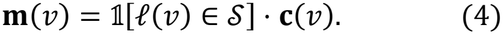

The expected fraction of regional voxels retained is (*B*/*P*)^3^. As for the ROI-level patterns, pseudo-patient volumes were generated by applying **x̃***_n_* = **x***_n_* ⊙ (**1** − **m**) to the subjects in ℐ_PT_. This construction produces a spatially sparse, non-contiguous ground truth, separating methods that recover the precise perturbed locations from those that merely highlight the surrounding anatomical region. Checkerboard patterns have precedent in evaluating spatial resolution limits in MRI reconstruction methods^31^; here the concept is adapted to assess the spatial precision of attribution methods.

#### 2.5.3 Model training and attribution map generation

A 3D EfficientNet-B1 was trained on each semi-synthetic dataset using five-fold cross-validation, following the training protocol of the brain age model, except for batch size 4, weight decay 1 × 10⁻⁴ and early-stopping patience of 20 epochs. After training, voxel-level attribution maps were generated for each validation subject using all seven XAI methods. Each participant’s absolute attribution map was min-max scaled to [0, 1]; the scaled maps were averaged within the CN and pseudo-PT subgroups (and across all participants), and each group mean was again min-max scaled to [0, 1].

A well-functioning XAI method should assign low attribution within the ground-truth mask for pseudo-PT subjects, since those voxels have been set to zero and carry no tissue signal predictive of chronological age. Unperturbed (CN) subjects retain non-zero signal in those locations and are expected to show non-trivial attribution there. This contrast between CN and pseudo-PT attribution is the basis for evaluation.

#### 2.5.4 Simulation Patterns

For ROI-level patterns, three patterns (**Figure 1A, B, and C**) of increasing spatial extent were designed to evaluate XAI performance as the ground-truth region grows. Pattern I covers the hippocampus and entorhinal cortex (0.88% of brain voxels). Pattern II extends Pattern I to include the temporal lobe white matter, angular gyrus, medial frontal cortex, posterior cingulate gyrus, and the lateral and inferior lateral ventricles (11.55% of brain voxels). Pattern III further extends to include the thalamus, and frontal, occipital, and parietal white matter (37.55% of brain voxels). **Supplementary Table S1** lists all included regions. Percentages are relative to brain voxels, defined as voxels that are non-zero in at least half of 50 randomly sampled cognitively normal volumes (the mask used to score the attribution maps).

**Figure 1.**
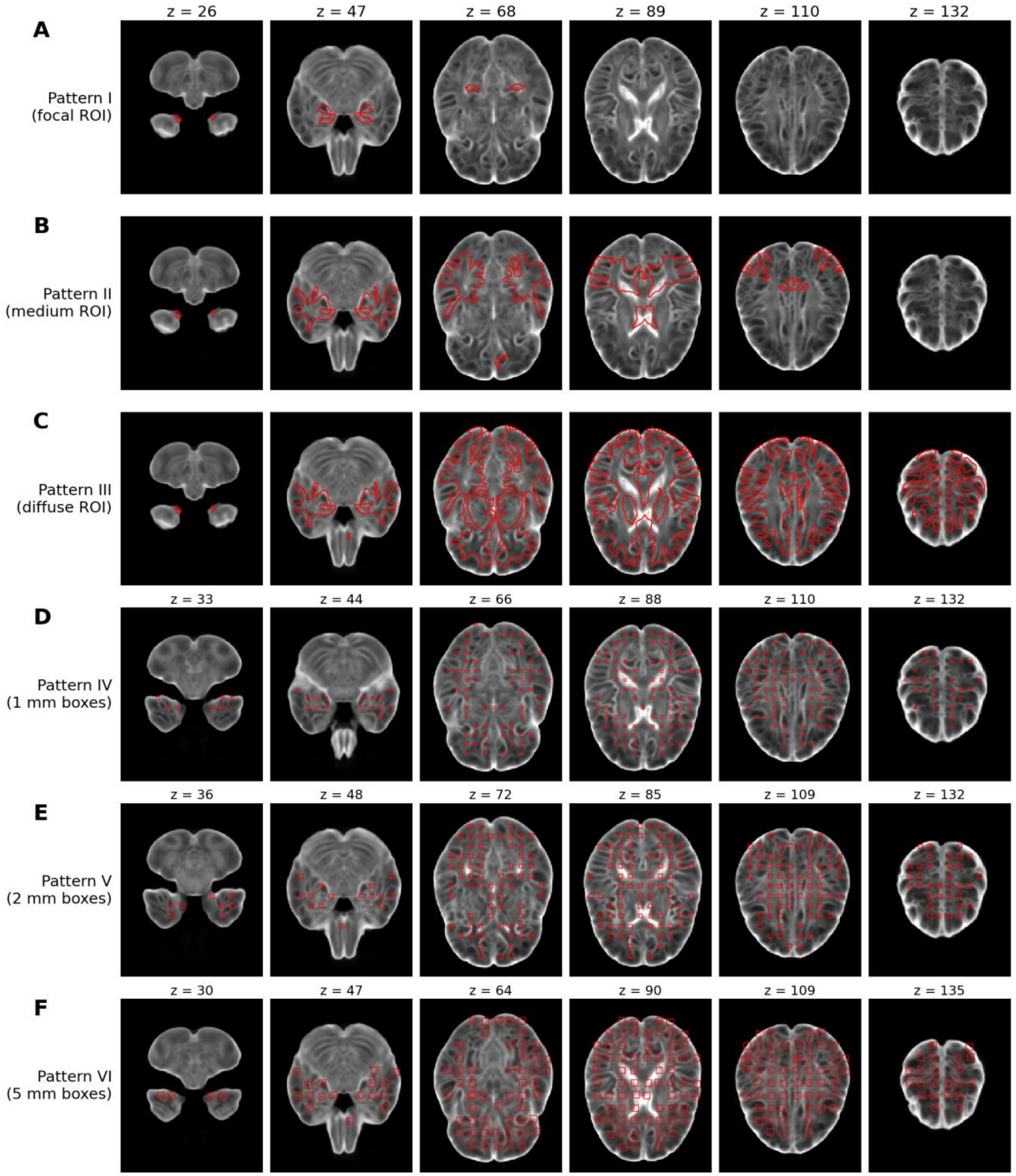
Ground truth masks for the six simulation patterns. Ground truth masks (red) overlaid on the mean of 50 cognitively normal brains at representative axial slices. (A) Pattern I: voxels in bilateral hippocampus and entorhinal cortex (0.88% of brain voxels). (B) Pattern II: Pattern I plus voxels in temporal white matter, angular gyrus, medial frontal cortex, posterior cingulate gyrus and the lateral and inferior lateral ventricles (11.55%). (C) Pattern III: Pattern II plus voxels in thalamus and frontal, occipital and parietal white matter (37.55%). (D–F) Patterns IV–VI: checkerboard subsets of the Pattern III regions with 1, 2 and 5 mm boxes at 10 mm spacing (0.03%, 0.17% and 1.42%). Checkerboard rows show the nearest slices containing boxes; 1 and 2 mm boxes are drawn as enlarged open squares for visibility. Brain voxels are those non-zero in at least half of the cognitively normal volumes. All voxels within each ground truth mask were set to zero intensity in pseudo-PT subjects.

Three checkerboard conditions test fine-grained spatial recovery at progressively coarser scales, applied within the Pattern III regions (**Figure 1D, E, and F)**. In each, the inter-box spacing was held fixed at *S* = 10 mm while the box edge B was varied, so that the conditions differ only in the granularity of the perturbed structure and not in its periodicity. Pattern IV uses *B* = 1 mm (single-voxel resolution, matching the 1 mm isotropic MNI spacing) giving a lattice period *P* = *B* + *S* = 11 mm; Pattern V uses *B* = 2 mm (*P* = 12 mm); and Pattern VI uses *B* = 5 mm (*P* = 15 mm). The corresponding fractions of the Pattern III regions retained as ground truth, (*B*/*P*)^3^, are 0.08%, 0.46%, and 3.70% respectively, equivalent to 0.03%, 0.17%, and 1.42% of brain voxels. All patterns used a grid phase offset of zero.

### 2.6 XAI evaluation on semi-synthetic experiments

#### 2.6.1 Scale-free metric

Because attribution methods differ in scale and distribution (Integrated Gradients and DeepLIFT produce heavy-tailed maps, GradCAM diffuse ones), a fixed threshold selects very different fractions of voxels for different methods; methods were therefore compared with a rank-based metric, the area under the receiver operating characteristic curve (ROC-AUC): the probability that a randomly chosen ground-truth voxel receives higher attribution than a randomly chosen brain voxel outside the ground truth, computed within each map. *AUC* depends only on voxel ranks and is unchanged by any monotonic rescaling. It was computed for CN (*AUC_CN_*) and pseudo-PT (*AUC_PT_*) maps, and the drop *ΔAUC* = *AUC_CN_* − *AUC_PT_* was the summary measure.

#### 2.6.2 Null controls

Three model-free maps were scored exactly as the attribution maps: (i) the absolute *z*-scored input volume, which approximates the model-independent component of input-multiplied methods (Integrated Gradients, DeepLIFT); (ii) the 3D Sobel edge magnitude of the input, which approximates the edge sensitivity of gradient methods without a reference input; and (iii) spatially smoothed Gaussian noise (*σ* = 4 voxels). A method was considered to localize the ground truth only if it exceeded its matched null control (*ΔAUC* of the method larger than *ΔAUC* of the null); because each method and pattern yields one value computed from group-mean maps, this comparison is descriptive.

#### 2.6.3 Model-randomization sanity check

Following Adebayo et al.,^32^ the weights of the trained real-data model were re-initialized cumulatively in ten steps, from the regression head (the fully connected output layer, then the final convolution) through the seven stages of the EfficientNet backbone to the input stem, using each layer’s default initialization. After each step, attribution maps were recomputed for 40 held-out participants of fold 0 (20 CN, 20 PT; Occlusion, 4 participants after four of the steps because of its cost) and compared with the trained-model map by Spearman rank correlation over brain voxels, the Dice overlap of the top 10% of brain voxels, and the structural similarity index averaged over three orthogonal central slices. To separate dependence on the weights from sampling noise, each method was also run twice on the trained model with different random seeds. A method whose maps stay similar to the trained-model map after randomization does not depend on what the model has learned.

### 2.7 Statistical analysis of attribution maps

All real-data analyses used the gradient map. Each participant’s attribution map was computed with the model of the fold in which that participant was held out. At each brain voxel, attribution was modeled by ordinary least squares as a function of group (CN versus PT), age, sex and cohort. Because group and cohort are strongly confounded (83% of CN participants came from the Knight ADRC and 76% of PT participants from ADNI; **Table 1**), the same model without the cohort term was also fitted within each cohort (ADNI: CN 182 versus PT 480; Knight ADRC: CN 896 versus AD 152). The group effect is reported as a covariate-adjusted Cohen’s *d*, *d* = *t*√(1/*n*_CN_ + 1/*n*_PT_), using *t* statistic of the group coefficient; positive values indicate higher attribution in CN participants. *P* values were corrected across brain voxels with the Benjamini–Hochberg false discovery rate (FDR)^33^ at *q* < 0.05, and voxels that did not survive correction were set to zero in the displayed maps.

**Table 1.** Participant characteristics.

| **Characteristic** | **CN** | **EMCI** | **LMCI** | **AD** | **PT (all)** | ***P*-value, (CN vs PT)** |
|---|---|---|---|---|---|---|
| *N* | 1078 | 176 | 157 | 299 | 632 |  |
| Age, mean (SD), years | 70.2 (8.5) | 71.2 (7.2) | 72.2 (7.5) | 74.0 (7.8) | 72.8 (7.7) | < 0.001 |
| Age range, years | 45.2 – 91.4 | 55.2 – 88.7 | 55.1 – 91.5 | 54.2 – 90.7 | 54.2 – 91.5 |  |
| Female, *n* (%) | 619 (57.4) | 75 (42.6) | 74 (47.1) | 120 (40.1) | 269 (42.6) | < 0.001 |
| MMSE, mean (SD) | 29.1 (1.2) | 28.3 (1.6) | 27.6 (1.8) | 24.0 (3.1) | 26.1 (3.2) | < 0.001 |
| MMSE missing, *n* | 6 | 0 | 0 | 4 | 4 |  |
| ADNI, *n* | 182 | 176 | 157 | 147 | 480 | < 0.001 |
| Knight ADRC, *n* | 896 | 0 | 0 | 152 | 152 |  |

Values are for the 1,710 participants included in group comparisons. A further 43 Knight ADRC participants with other clinical diagnoses (uncertain or non-AD dementia) were used to train the model but were excluded from group comparisons. AD combines ADNI AD (*n* = 147) and Knight ADRC AD dementia (*n* = 152); PT = EMCI + LMCI + AD. *P* values compare CN with all PT participants: Welch’s *t* test for age and MMSE, *χ<sup>2</sup>* test for sex and cohort (cohort row: ADNI versus Knight ADRC). MMSE, Mini-Mental State Examination.

### 2.8 Association with dementia severity

The Clinical Dementia Rating Sum of Boxes (CDR-SB) was obtained was obtained for both cohorts: in ADNI from the visit matched to the MRI, and in the Knight ADRC as the sum of the six CDR box scores of the assessment closest to the MRI session. Scores from assessments more than 180 days from the scan were treated as missing. Of the 1,710 participants in the group comparisons, 1,594 had a CDR-SB score; 38 had no score and 78 had no assessment within 180 days. Using the same gradient maps and held-out-fold models as the group comparison, attribution at each brain voxel was regressed by ordinary least squares on CDR-SB, age, sex and cohort in the 596 patients (EMCI, LMCI and AD), which was the primary model. Because CDR-SB is skewed, the model was repeated with CDR-SB replaced by its rank scaled to [0, 1]. To test whether the association extended beyond diagnostic stage, the primary model was refitted with indicators for LMCI and AD. Associations are reported as partial correlations, 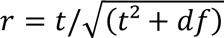, where *t* is the *t* statistic of the CDR-SB coefficient and *df* the residual degrees of freedom; negative values indicate lower attribution with worse CDR-SB. *P* values were FDR-corrected across brain voxels at *q* < 0.05.

## 3 RESULTS

### 3.1 Participant characteristics

**Table 1** summarizes participant characteristics. PT participants were older than CN participants (72.8 ± 7.7 versus 70.2 ± 8.5 years; Welch’s *t* = 6.39, *P* < 0.001), less often female (42.6% versus 57.4%; *χ²* = 34.6, *P* < 0.001) and had lower Mini-Mental State Examination (MMSE) scores (26.1 ± 3.2 versus 29.1 ± 1.2). Cohort composition differed markedly: 83.1% of CN participants came from the Knight ADRC, whereas 75.9% of PT participants came from ADNI (*χ²* = 583.4, *P* < 0.001).

### 3.2 Brain age model performance

The 3D EfficientNet-B1 model achieved an MAE of 4.02 years, RMSE of 5.13 years, Pearson correlation of 0.784, and *R²* of 0.614 across five-fold cross-validation. Fold-wise validation MAE ranged from 3.88 to 4.15 years. Residuals showed the regression-to-the-mean bias typical of brain age models, with younger participants over-predicted and older participants under-predicted; this bias was corrected when computing the brain age gap.

After removing the age dependence estimated in CN participants (*gap* = 28.65 − 0.414 × *age*), the mean brain age gap was 0.0 ± 3.7 years in CN, 1.3 ± 3.4 in EMCI, 1.9 ± 3.4 in LMCI and 3.3 ± 3.5 in AD participants (**Supplementary Table S2**, **Figure 2**). Adjusted for age, sex and cohort, the gap differed between groups (*F*(3, 1703) = 58.8, *P* < 0.001) and was larger than in CN for EMCI (+1.3 years; 95% CI, 0.6 to 2.0), LMCI (+1.9; 1.2 to 2.7) and AD (+3.3; 2.8 to 3.8; all Holm-adjusted *P* < 0.001). The AD difference was present within each cohort (ADNI, +3.7 years, 2.9 to 4.4; Knight ADRC, +3.0, 2.4 to 3.7), and cohort itself was not associated with the gap (*P* = 0.97).

**Figure 2.**
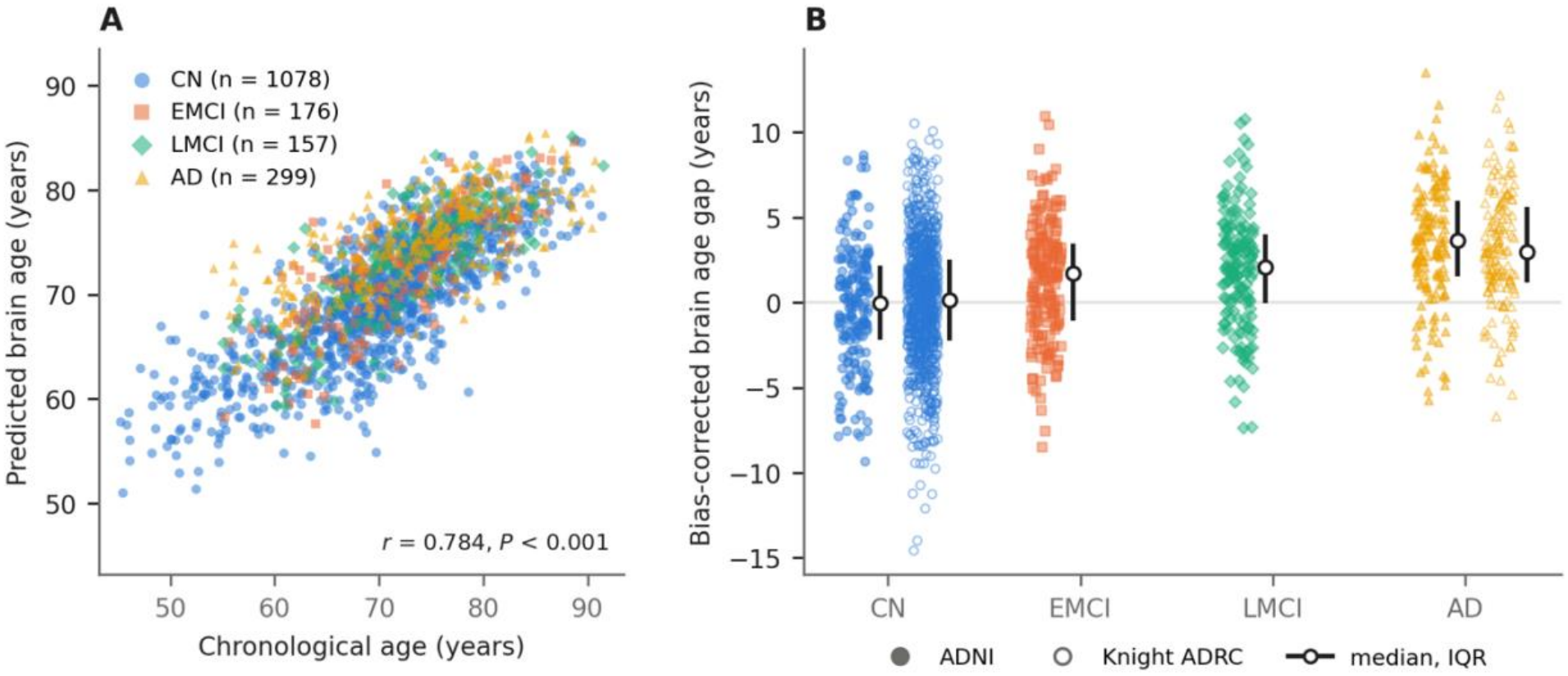
Predicted brain age by diagnostic group. (A) Out-of-fold predicted versus chronological age for CN, EMCI, LMCI and AD participants (Pearson *r* and *P* shown). (B) Age-bias-corrected brain age gap by group, shown separately for ADNI (filled markers) and Knight ADRC (open markers) because group and cohort are confounded; black markers and bars show the median and interquartile range. The bias model (*BAG* = *a* + *b* · *age*) was fitted in CN participants.

### 3.3 Spatial correctness

All six simulation models predicted age with validation MAEs of 3.9 to 4.2 years (**Table 2**). After per-volume *z*-scoring, a zeroed voxel took a value of −0.57 to −0.60 SD, identical to extracerebral background, whereas the median absolute *z*-value of brain tissue was 0.91 to 1.00. Input-multiplied methods (Integrated Gradients, DeepLIFT) therefore receive part of their pseudo-PT suppression from the input magnitude alone, which the model-free |input| null captures. Input-multiplied methods showed large CN-to-pseudo-PT drops in ground-truth AUC (*ΔAUC*) on Patterns I–III (**Table 3**), but the model-free |input| map produced comparable drops: Integrated Gradients did not exceed this null on any pattern, and DeepLIFT exceeded it clearly only on Pattern I (by 0.10). Among methods that do not multiply by the input, the Gradient map showed the largest drops (0.38, 0.25 and 0.30), exceeding both the Sobel edge null (at most 0.20) and the smoothed-noise null (at most 0.06). Guided GradCAM exceeded its null only on Pattern I, GradCAM on Patterns I and II and Occlusion on Patterns II and III, and KernelSHAP never exceeded the noise null by more than 0.02. **Figure 3** shows the corresponding pseudo-PT group maps for Pattern II.

**Figure 3.**
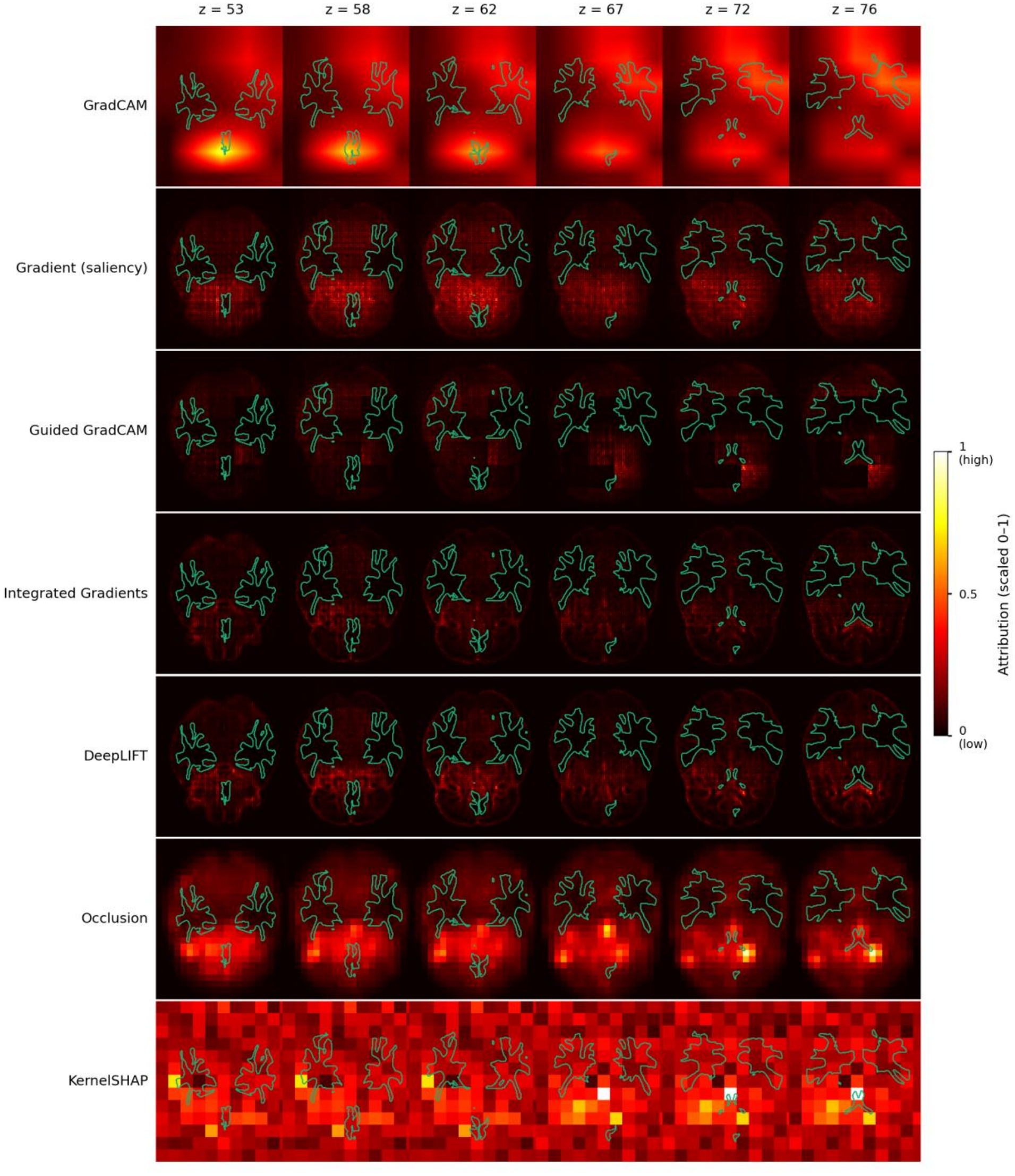
Pseudo-PT group attribution maps for seven XAI methods across six axial slices. Group-averaged attribution maps for pseudo-PT subjects for the seven XAI methods (rows) on Pattern II at six representative axial levels. Green contours delineate the ground-truth mask, regions set to zero intensity in all pseudo-PT subjects. A well-performing XAI method should show low attribution (dark) within the green contours, reflecting correct suppression of attribution in blank tissue. Each participant’s map was min–max scaled to [0, 1] before averaging, and the group mean was rescaled to [0, 1]; the colorbar applies to all panels.

**Table 2.** Simulation model performance.

| **Pattern** | **Ground truth removed** | **Brain voxels (%)** | **Validation MAE, years** |
|---|---|---|---|
| I | Whole regions (focal) | 0.88 | 3.95 ± 0.24 |
| II | Whole regions (medium) | 11.55 | 4.16 ± 0.30 |
| III | Whole regions (diffuse) | 37.55 | 4.16 ± 0.08 |
| IV | 1 mm boxes in Pattern III regions | 0.03 | 3.93 ± 0.21 |
| V | 2 mm boxes in Pattern III regions | 0.17 | 3.96 ± 0.22 |
| VI | 5 mm boxes in Pattern III regions | 1.42 | 3.98 ± 0.19 |

Validation mean absolute error (MAE) of the brain age model trained on each semi-synthetic dataset, mean ± SD across the five folds. Ground truth is given as the percentage of brain voxels removed in pseudo-PT participants.

**Table 3.** Drop in ground-truth ROC-AUC from CN to pseudo-PT attribution maps (*ΔAUC*) for each method and simulation pattern.

|  | **Region patterns** |  |  | **Checkerboard patterns** |  |  |
| **Method** | **I** | **II** | **III** | **IV (1 mm)** | **V (2 mm)** | **VI (5 mm)** |
|---|---|---|---|---|---|---|
| *Null: Sobel edges* | *0.01* | *0.20* | *0.19* | *0.00* | *−0.44* | *−0.30* |
| Gradient | **0.38** | **0.25** | **0.30** | −0.03 | **0.04** | **0.14** |
| Guided GradCAM | **0.24** | 0.14 | 0.17 | **0.05** | **0.01** | **0.14** |
| *Null: \|input\|* | *0.40* | *0.41* | *0.39* | *0.26* | *0.28* | *0.29* |
| Integrated Gradients | 0.34 | 0.34 | 0.37 | 0.13 | 0.18 | 0.25 |
| DeepLIFT | **0.50** | **0.42** | **0.40** | 0.13 | 0.20 | 0.28 |
| *Null: smoothed noise* | *0.06* | *0.00* | *0.02* | *0.03* | *−0.02* | *0.02* |
| GradCAM | **0.15** | **0.11** | −0.03 | −0.04 | **0.01** | −0.05 |
| Occlusion | 0.02 | **0.18** | **0.14** | −0.02 | **0.00** | −0.02 |
| KernelSHAP | −0.14 | **0.02** | **0.04** | 0.00 | −0.03 | 0.02 |

*ΔAUC = AUC<sub>CN</sub> − AUC<sub>PT</sub>*, where AUC is the probability that a ground-truth voxel receives higher attribution than a brain voxel outside the ground truth; positive values mean that attribution in the ground truth falls when the tissue is removed. Null rows (italic) are model-free maps processed identically to the attribution maps. Bold marks values above the method’s matched null: |input| for Integrated Gradients and DeepLIFT, Sobel edges for Gradient and Guided GradCAM, and smoothed noise for GradCAM, Occlusion and KernelSHAP. Values are computed from group-mean maps (one value per method and pattern) and carry no uncertainty estimate; bold indicates direction only.

### 3.4 Spatial localization

No method separated the 1 mm checkerboard (Pattern IV) from the nulls: the Gradient map, GradCAM, Guided GradCAM, Occlusion and KernelSHAP had *ΔAUC* between −0.04 and 0.05, close to zero like the Sobel (0.00) and smoothed-noise (0.03) nulls, and Integrated Gradients and DeepLIFT (both 0.13) fell below the |input| null (0.26). At 2 mm and 5 mm (Patterns V and VI), the Gradient map (0.04 and 0.14) and Guided GradCAM (0.01 and 0.14) showed small positive drops even though removing the boxes added edges to the pseudo-PT images (Sobel null, −0.44 and −0.30), whereas Integrated Gradients (0.18 and 0.25) and DeepLIFT (0.20 and 0.28) remained at or below the |input| null (0.28 and 0.29).

### 3.5 Model-randomization check

Re-initializing only the regression head already lowered the similarity of the GradCAM, gradient, Integrated Gradients, DeepLIFT and Occlusion maps to their trained-model maps (Spearman *ρ*, 0.69 to 0.82), and similarity generally kept falling as deeper layers were randomized (**Supplementary Figure S1**). With every layer re-initialized, gradient (*ρ* = 0.10) and GradCAM (*ρ* = 0.24) maps were largely unrelated to the trained maps, and Occlusion maps became flat because the randomized model’s output no longer varied with the input (*ρ* = 0.10 with all layers down to stage 4 re-initialized). Integrated Gradients and DeepLIFT maps, in contrast, kept about half of their trained-model rank structure (*ρ* = 0.46 and 0.45; top-10% Dice, 0.33 and 0.28) and still traced the brain outline and sulci of the input (**Supplementary Figure S2**), consistent with the |input| component found in the simulation. Guided GradCAM similarity fluctuated around zero from the first step (*ρ* = −0.50 after re-initializing the final convolution). KernelSHAP maps were not reproducible: two runs on the trained model with different random seeds correlated at *ρ* = 0.01 (top-10% Dice, 0.11, about the chance level of 0.10 for a 10% voxel set), so its similarity after randomization (*ρ* between −0.03 and 0.04 at every step) reflects sampling noise rather than dependence on the weights.

### 3.6 Brain voxels explaining healthy aging versus aging with cognitive impairment

On the basis of the simulation and randomization results, the gradient map was used for the clinical comparison. After adjustment for age, sex and cohort, gradient attribution differed between CN and PT participants in 364,503 of 1,711,414 brain voxels (21.3%; FDR *q* < 0.05; **Figure 4**). The effects were small (median *|d|* among significant voxels, 0.17; maximum, 0.39), and 78% of the significant voxels showed higher attribution in CN participants. Without adjustment, 46.8% of brain voxels were significant; adjustment reduced the extent but kept the spatial pattern (correlation between the adjusted and unadjusted *d* maps, *r* = 0.95).

**Figure 4.**
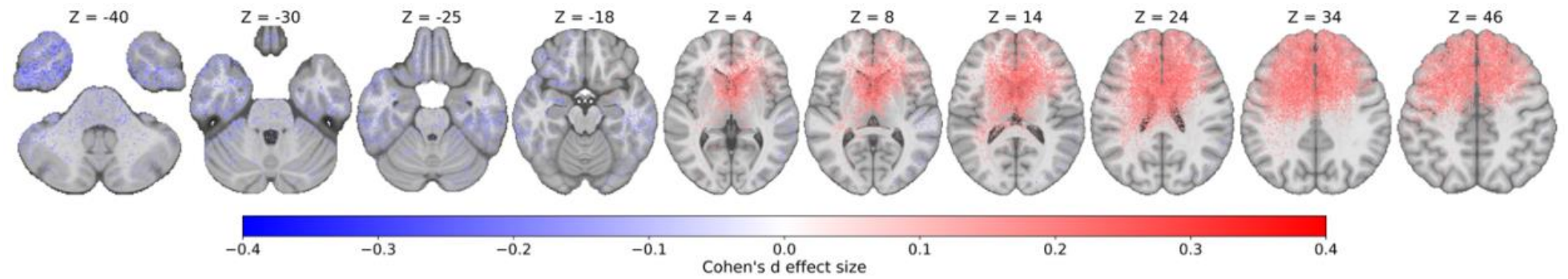
Voxel-wise Cohen’s *d* Map of Gradient Attribution Differences Between CN and MCI/AD Participants, Adjusted for Age, Sex and Cohort. Voxel-wise Cohen’s *d* effect sizes for gradient attribution differences between CN and MCI/AD participants are shown across 10 representative axial slices (Z = −40 to +46) in MNI space. Red indicates greater attribution in CN participants, whereas blue indicates greater attribution in MCI/AD participants. Only voxels surviving FDR correction (*q* < 0.05) are colored, with color intensity representing effect size magnitude. CN participants showed greater attribution in the caudate, fornix, cingulate and medial frontal regions, whereas MCI/AD participants showed greater attribution in the temporal pole, entorhinal cortex and inferior temporal gyrus. Effect sizes are covariate-adjusted Cohen’s *d* from a voxel-wise linear model including age, sex and cohort; maps within each cohort are shown in **Supplementary Figure S3**.

Higher attribution in CN participants was concentrated in deep and medial structures: the caudate nuclei (87% of left and 79% of right caudate voxels significant), the fornix (81% and 84%), the middle cingulate gyri, the medial superior frontal gyri and supplementary motor cortex, the posterior limbs of the internal capsule, the corpus callosum and the lateral ventricles. Higher attribution in patients was found in the medial and inferior temporal lobe, most strongly in the right temporal pole (40% of voxels), the right entorhinal cortex (35%) and the inferior temporal gyri (right, 34%; left, 26%), followed by the right posterior orbital gyrus (23%), the fusiform gyri, the brainstem and the left entorhinal cortex.

The same pattern appeared within each cohort (**Supplementary Figure S3**). With smaller samples, fewer voxels survived correction (ADNI, CN 182 versus PT 480: 30,796 voxels, 1.8% of the brain; Knight ADRC, CN 896 versus AD 152: 146,082 voxels, 8.5%), but the effects were larger (median *|d|*, 0.32 and 0.29), 88% and 82% of significant voxels showed higher attribution in CN participants, the caudate, fornix and middle cingulate gyrus ranked among the regions with the largest CN-higher extent in both cohorts, and the right temporal pole, entorhinal cortex and inferior temporal gyrus showed the largest patient-higher extent in both. The within-cohort *d* maps correlated with the pooled adjusted map at *r* = 0.90 (ADNI) and *r* = 0.93 (Knight ADRC).

### 3.7 Association with dementia severity

Among the 596 patients, gradient attribution was associated with CDR-SB, adjusted for age, sex and cohort, in 46,696 brain voxels (2.7%; FDR *q* < 0.05; median |partial *r*|, 0.15; **Figure 5B**). Of these, 91% showed lower attribution with worse CDR-SB, most extensively in the caudate (41% of left and 27% of right caudate voxels), the fornix (37% left, 31% right), the lateral ventricles, the corpus callosum, the posterior limbs of the internal capsule and the cingulate gyri; the positive associations were sparse and lay in the cerebellum, the brainstem and the left temporal gyri (at most 2% of any region). Without correction (*P* < 0.05), the same pattern extended over 301,820 voxels (17.6%; **Figure 5A**). Rank-transformed CDR-SB gave the same pattern (87,941 voxels, 5.1%; 88% lower with worse CDR-SB; *r* = 0.98 between the two maps). Both maps correlated negatively with the pooled adjusted *d* map (*r* = −0.69): voxels with higher attribution in CN than in patients also lost attribution with worse CDR-SB. No voxel remained significant when LMCI and AD indicators were added to the model, so the association reflected differences between diagnostic stages rather than severity within a stage.

**Figure 5.**
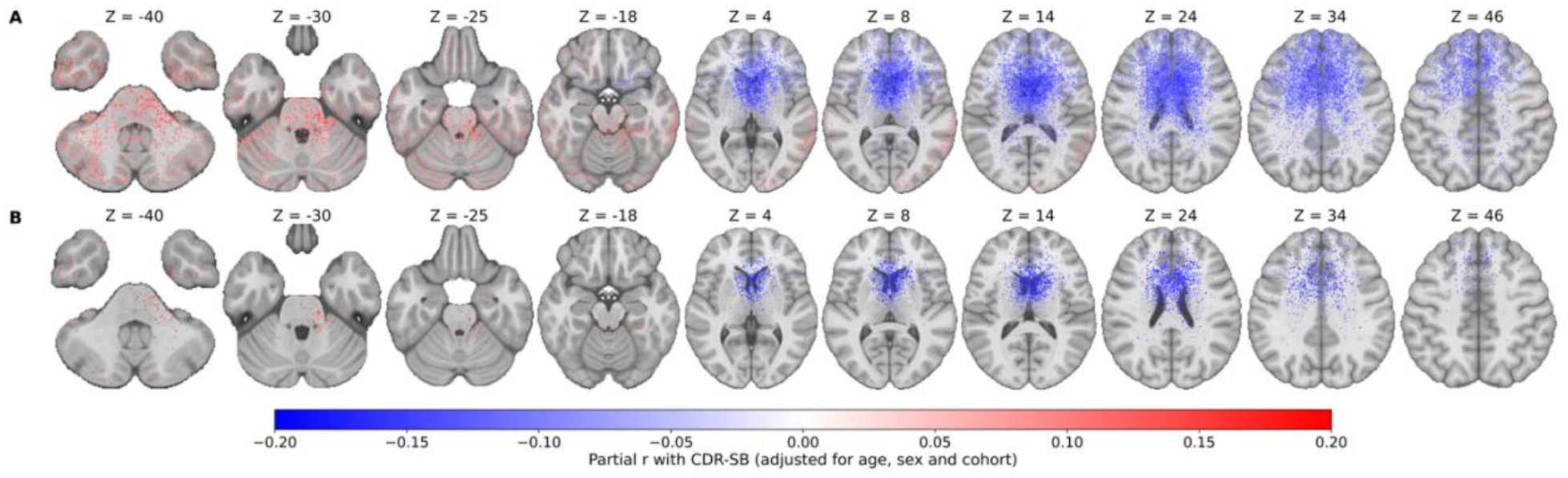
Voxel-wise Association Between Gradient Attribution and clinical severity in MCI/AD Participants, Adjusted for Age, Sex and Cohort. Partial correlation between gradient attribution and CDR-SB among the 596 MCI/AD participants of both cohorts, from a voxel-wise linear model including age, sex and cohort, shown across 10 representative axial slices in MNI space. (A) Voxels with uncorrected *P* < 0.05, shown for reference. (B) Voxels surviving FDR correction (*q* < 0.05) over the number of voxels. Blue indicates lower attribution with worse (higher) CDR-SB, whereas red indicates higher attribution with worse CDR-SB; color intensity represents the magnitude of the partial correlation, on the same scale in both panels.

## 4 DISCUSSION

This study paired simulation-based validation of XAI methods with a voxel-wise clinical comparison, so that attribution maps were compared between groups only after establishing which maps reflect the model. With the validated gradient map, a model trained solely to predict chronological age showed differences in the anatomical features contributing to its predictions between CN individuals and MCI/AD patients, and these differences followed disease stage. Our results suggest that these voxel-level differences in model attribution may partly reflect the differential weighting of age-sensitive cortical, subcortical, and white matter structures across clinical groups. The rise of the brain age gap with clinical stage likewise shows that the age-trained model’s predictions carried disease-related deviation without disease labels.

The regions with greater attribution in CN participants are involved in executive function, motor planning, and memory, and are affected by both normal aging and neurodegenerative processes. Age-related structural changes have been documented in frontal and other cortical regions,^17^ while the caudate nuclei and internal capsule contribute to frontostriatal circuits involved in cognitive and behavioral regulation. The fornix, a major white matter pathway connecting hippocampal circuitry, has been associated with memory impairment in MCI and AD.^34,35^ Many of these structures border the lateral ventricles (caudate nuclei, fornix, corpus callosum, internal capsule), and the lateral ventricles themselves showed higher attribution in CN participants, so part of this pattern may reflect the tissue–cerebrospinal fluid boundary, which shifts as the ventricles enlarge with age and disease, rather than the function of these structures.

In contrast, the medial and inferior temporal regions with greater attribution in MCI/AD participants belong to the cortical signature of AD-related atrophy, and the entorhinal cortex and temporal pole are among the earliest affected.^18,19^ However, these findings cannot be attributed specifically to AD pathology because the patient group also includes individuals with MCI. Because the effects were small, the maps describe group tendencies rather than markers for individual participants. Taken together, these findings are consistent with evidence that normal aging and AD-related neurodegeneration affect partly overlapping but distinct anatomical regions. The voxel-wise maps also show that these differences did not follow region boundaries: they covered most of some structures but only parts of others, which a test on region averages would dilute. Although the model was trained to predict chronological age without diagnostic labels, the observed differences suggest that it assigns different relative importance to anatomical voxel features across clinical groups. These differences should not be interpreted as direct measures of regional neurodegeneration or as evidence that the model can independently distinguish AD from normal aging.

The severity analysis ties these group differences to clinical status, but at the level of disease stage rather than severity within a stage. A plausible explanation for the loss of attribution with severity is atrophy. In the simulation, removing tissue lowered gradient attribution in the removed region, and the caudate, fornix and adjacent white matter border the lateral ventricles, which enlarge as tissue is lost. Lower attribution in these structures with greater severity may therefore reflect less tissue for the model to respond to rather than a change in how the model weighs them; adjusting for ventricular or regional volume would test this.

Our simulation framework provides a validation step that is often missing in XAI studies of neuroimaging models, where attribution maps are usually judged qualitatively against anatomical expectations, so that a map highlighting the hippocampus appears to confirm expectations whether or not the model responds to signal there. Two lessons from it apply to other ground-truth benchmarks. First, each method needs a model-free null that mimics its own bias: removing tissue changes the input itself, so input-multiplied methods can appear to localize the ground truth without using the model. Second, the score must not depend on the scale of the map, because thresholds on min–max-scaled maps reflect each method’s value distribution rather than its localization. The randomization check adds a third: a map that keeps its structure after the weights are re-initialized is insensitive to the model rather than robust.

Our simulation also indicates the spatial scale at which voxel-wise attribution maps can be interpreted. Because the gradient map was reliable at the scale of regions and of a few millimeters but not of single voxels, the clinical effects, which span whole structures, fall within the range that the simulation supports. Voxel-wise testing therefore remains useful because it does not assume region boundaries in advance, but individual voxels should not be read as precise localizations; gradient-based maps can look anatomically plausible without being reliable at that resolution.^36^ More generally, the checkerboard patterns offer a way to establish the resolution limit of any attribution method before it is applied to clinical data.

This study has limitations. The blank-ground-truth simulation is an extreme perturbation that is likely easier to detect than the graded volumetric changes of neurodegeneration, and the evaluation covers a single architecture trained on voxel-wise volumetric maps. Cohort and diagnosis were strongly confounded and images were not harmonized across scanners; adjusting for cohort and repeating the comparison within each cohort reproduced the main pattern, but residual site effects cannot be excluded. Model performance may be slightly optimistic because the validation fold was also used for early stopping. The randomization check used one fold and 40 participants, and the severity analysis was cross-sectional and did not adjust for regional volume, so it cannot separate attribution changes from atrophy.

In summary, the gradient map was the only method whose maps both exceeded model-free null maps in the simulation and depended on the learned weights, which supports its use for the clinical comparison in experimental data while underscoring the importance of simulation-based validation as a complement to qualitative interpretation. Beyond the CDR-SB, future investigations linking regional volumetric attribution patterns to amyloid and tau pathology and to longitudinal clinical outcomes may help establish their biological and clinical relevance. As brain age modeling moves toward clinical translation, rigorous evaluation of the interpretability tools used to explain these models will be needed to show what these models rely on and where they fail.

## Data Availability

ADNI data are available to qualified researchers at adni.loni.usc.edu upon approval of a data use application. Knight ADRC data are available on request to the Knight ADRC, subject to its data-sharing policies. Codes will be made available upon request.

## ACKNOWLEDGEMENTS

This study was funded by NIH grant number K01AG083230.

Data collection and sharing for the Alzheimer’s Disease Neuroimaging Initiative (ADNI) is funded by the National Institute on Aging (National Institutes of Health Grant U19 AG024904). The grantee organization is the Northern California Institute for Research and Education. In the past, ADNI has also received funding from the National Institute of Biomedical Imaging and Bioengineering, the Canadian Institutes of Health Research, and private sector contributions through the Foundation for the National Institutes of Health (FNIH) including generous contributions from the following: AbbVie, Alzheimer’s Association; Alzheimer’s Drug Discovery Foundation; Araclon Biotech; BioClinica, Inc.; Biogen; Bristol-Myers Squibb Company; CereSpir, Inc.; Cogstate; Eisai Inc.; Elan Pharmaceuticals, Inc.; Eli Lilly and Company; EuroImmun; F. Hoffmann-La Roche Ltd and its affiliated company Genentech, Inc.; Fujirebio; GE Healthcare; IXICO Ltd.; Janssen Alzheimer Immunotherapy Research & Development, LLC.; Johnson & Johnson Pharmaceutical Research &Development LLC.; Lumosity; Lundbeck; Merck & Co., Inc.; Meso Scale Diagnostics, LLC.; NeuroRx Research; Neurotrack Technologies; Novartis Pharmaceuticals Corporation; Pfizer Inc.; Piramal Imaging; Servier; Takeda Pharmaceutical Company; and Transition Therapeutics.

The resources provided by the Charles F. and Joanne Knight Alzheimer Disease Research Center for doi: 10.17632/sf7gxzdn63 were supported by the National Institutes of Health under award numbers P30AG066444, P01AG03991, P01AG026276, R01AG078964, RF1AG044546, RF1AG071706, RF1AG058501, and P30NS048056. We extend our sincere gratitude to the Knight ADRC research participants and their study partners for their invaluable time, contributions, and dedication to advancing this research. We also acknowledge the Knight ADRC Cores and Projects for their essential efforts in conducting, curating, and disseminating these datasets.

## CONFLICT OF INTERESTS

All authors declare no financial or non-financial competing interests.

## ETHICS DECLARATION

Data used in this study were obtained from the Alzheimer’s Disease Neuroimaging Initiative (ADNI) and the Knight Alzheimer Disease Research Center (Knight ADRC) at Washington University in St. Louis. Institutional review board (IRB) approvals were obtained at each participating institution of these cohorts in accordance with the Declaration of Helsinki, and written informed consent was obtained from all participants or their authorized representatives before enrollment. The Washington University in St. Louis IRB approved the use of these existing data for the present study.

## Notes

### Competing Interest Statement

The authors have declared no competing interest.

## REFERENCES

1. Cole JH, Ritchie SJ, Bastin ME, et al. Brain age predicts mortality. Mol Psychiatry. 2018;23(5):1385–1392. doi:10.1038/mp.2017.62

2. Franke K, Gaser C. Ten Years of BrainAGE as a Neuroimaging Biomarker of Brain Aging: What Insights Have We Gained? Front Neurol. 2019;10:789. doi:10.3389/fneur.2019.00789

3. Smith SM, Elliott LT, Alfaro-Almagro F, et al. Brain aging comprises many modes of structural and functional change with distinct genetic and biophysical associations. Elife. 2020;9:e52677. doi:10.7554/eLife.52677

4. Gaser C, Franke K, Klöppel S, Koutsouleris N, Sauer H. BrainAGE in Mild Cognitive Impaired Patients: Predicting the Conversion to Alzheimer’s Disease. PLoS One. 2013;8(6):e67346. doi:10.1371/journal.pone.0067346

5. Peng H, Gong W, Beckmann CF, Vedaldi A, Smith SM. Accurate brain age prediction with lightweight deep neural networks. Medical Image Analysis. 2021;68:101871. doi:10.1016/j.media.2020.101871

6. Bashyam VM, Erus G, Doshi J, et al. MRI signatures of brain age and disease over the lifespan based on a deep brain network and 14 468 individuals worldwide. Brain. 2020;143(7):2312–2324. doi:10.1093/brain/awaa160

7. Springenberg J, Dosovitskiy A, Brox T, Riedmiller MA. Striving for Simplicity: The All Convolutional Net. CoRR. Published online December 21, 2014. Accessed September 17, 2026. https://www.semanticscholar.org/paper/Striving-for-Simplicity%3A-The-All-Convolutional-Net-Springenberg-Dosovitskiy/33af9298e5399269a12d4b9901492fe406af62b4

8. Sundararajan M, Taly A, Yan Q. Axiomatic attribution for deep networks. In: *Proceedings of the 34th International Conference on Machine Learning - Volume 70*. ICML’17. JMLR.org; 2017:3319-3328. Accessed September 17, 2026. https://dl.acm.org/doi/10.5555/3305890.3306024

9. Shrikumar A, Greenside P, Kundaje A. Learning important features through propagating activation differences. In: *Proceedings of the 34th International Conference on Machine Learning - Volume 70*. ICML’17. JMLR.org; 2017:3145–3153. Accessed June 3, 2026. https://dl.acm.org/doi/10.5555/3305890.3306006

10. Levakov G, Rosenthal G, Shelef I, Raviv TR, Avidan G. From a deep learning model back to the brain-Identifying regional predictors and their relation to aging. Hum Brain Mapp. 2020;41(12):3235–3252. doi:10.1002/hbm.25011

11. Barredo Arrieta A, Díaz-Rodríguez N, Del Ser J, et al. Explainable Artificial Intelligence (XAI): Concepts, taxonomies, opportunities and challenges toward responsible AI. Information Fusion. 2020;58:82–115. doi:10.1016/j.inffus.2019.12.012

12. Nauta M, Trienes J, Pathak S, et al. From Anecdotal Evidence to Quantitative Evaluation Methods: A Systematic Review on Evaluating Explainable AI. ACM Comput Surv. 2023;55(13s):1–42. doi:10.1145/3583558

13. Saeed W, Omlin C. Explainable AI (XAI): A systematic meta-survey of current challenges and future opportunities. Knowledge-Based Systems. 2023;263:110273. doi:10.1016/j.knosys.2023.110273

14. Salahuddin Z, Woodruff HC, Chatterjee A, Lambin P. Transparency of deep neural networks for medical image analysis: A review of interpretability methods. Computers in Biology and Medicine. 2022;140:105111. doi:10.1016/j.compbiomed.2021.105111

15. Dyrba M, Hanzig M, Altenstein S, et al. Improving 3D convolutional neural network comprehensibility via interactive visualization of relevance maps: evaluation in Alzheimer’s disease. Alz Res Therapy. 2021;13(1):191. doi:10.1186/s13195-021-00924-2

16. De Bonis MLN, Fasano G, Lombardi A, et al. Explainable brain age prediction: a comparative evaluation of morphometric and deep learning pipelines. Brain Inf. 2024;11(1):33. doi:10.1186/s40708-024-00244-9

17. Fjell AM, Walhovd KB, Fennema-Notestine C, et al. One-Year Brain Atrophy Evident in Healthy Aging. J Neurosci. 2009;29(48):15223–15231. doi:10.1523/JNEUROSCI.3252-09.2009

18. Dickerson BC, Bakkour A, Salat DH, et al. The cortical signature of Alzheimer’s disease: regionally specific cortical thinning relates to symptom severity in very mild to mild AD dementia and is detectable in asymptomatic amyloid-positive individuals. Cereb Cortex. 2009;19(3):497–510. doi:10.1093/cercor/bhn113

19. Ottoy J, Owsicki N, Bilgel M, et al. Recent advances in neuroimaging of Alzheimer’s disease and related dementias. Alzheimers Dement. 2025;21(9):e70648. doi:10.1002/alz.70648

20. Tan M, Le QV. EfficientNet: Rethinking Model Scaling for Convolutional Neural Networks. *arXiv*. Preprint posted online September 11, 2020:arXiv:1905.11946. doi:10.48550/arXiv.1905.11946

21. Paszke A, Gross S, Massa F, et al. PyTorch: an imperative style, high-performance deep learning library. In: *Proceedings of the 33rd International Conference on Neural Information Processing Systems*. Curran Associates Inc.; 2019:8026-8037. Accessed September 17, 2026. https://dl.acm.org/doi/10.5555/3454287.3455008

22. Cardoso MJ, Li W, Brown R, et al. MONAI: An open-source framework for deep learning in healthcare. Published online 2022. doi:10.48550/ARXIV.2211.02701

23. Pedregosa F, Varoquaux G, Gramfort A, et al. Scikit-learn: Machine Learning in Python. Journal of Machine Learning Research. 2011;12(85):2825–2830.

24. Selvaraju RR, Cogswell M, Das A, Vedantam R, Parikh D, Batra D. Grad-CAM: Visual Explanations from Deep Networks via Gradient-Based Localization. In: *2017 IEEE International Conference on Computer Vision (ICCV)*. 2017:618–626. doi:10.1109/ICCV.2017.74

25. Simonyan K, Vedaldi A, Zisserman A. Deep Inside Convolutional Networks: Visualising Image Classification Models and Saliency Maps. *arXiv*. Preprint posted online April 19, 2014:arXiv:1312.6034. doi:10.48550/arXiv.1312.6034

26. Mudrakarta PK, Taly A, Sundararajan M, Dhamdhere K. Did the Model Understand the Question? In: Gurevych I, Miyao Y, eds. Proceedings of the 56th Annual Meeting of the Association for Computational Linguistics (Volume 1: Long Papers). Association for Computational Linguistics; 2018:1896–1906. doi:10.18653/v1/P18-1176

27. Zeiler MD, Fergus R. Visualizing and Understanding Convolutional Networks. In: Fleet D, Pajdla T, Schiele B, Tuytelaars T, eds. Vol 8689. Lecture Notes in Computer Science. Springer International Publishing; 2014:818–833. doi:10.1007/978-3-319-10590-1_53

28. Lundberg SM, Lee SI. A unified approach to interpreting model predictions. In: *Proceedings of the 31st International Conference on Neural Information Processing Systems*. NIPS’17. Curran Associates Inc.; 2017:4768-4777. Accessed September 17, 2026. https://dl.acm.org/doi/10.5555/3295222.3295230

29. Kokhlikyan N, Miglani V, Martin M, et al. Captum: A unified and generic model interpretability library for PyTorch. *arXiv*. Preprint posted online September 16, 2020:arXiv:2009.07896. doi:10.48550/arXiv.2009.07896

30. Hesse R, Schaub-Meyer S, Roth S. FunnyBirds: A Synthetic Vision Dataset for a Part-Based Analysis of Explainable AI Methods. In: *2023 IEEE/CVF International Conference on Computer Vision (ICCV)*. 2023:3958–3968. doi:10.1109/ICCV51070.2023.00368

31. Chan CC, Haldar JP. Local perturbation responses and checkerboard tests: Characterization tools for nonlinear MRI methods. Magnetic Resonance in Medicine. 2021;86(4):1873–1887. doi:10.1002/mrm.28828

32. Adebayo J, Gilmer J, Muelly M, Goodfellow I, Hardt M, Kim B. Sanity checks for saliency maps. In: *Proceedings of the 32nd International Conference on Neural Information Processing Systems*. NIPS’18. Curran Associates Inc.; 2018:9525–9536. Accessed November 25, 2026. https://dl.acm.org/doi/10.5555/3327546.3327621

33. Benjamini Y, Hochberg Y. Controlling the False Discovery Rate: A Practical and Powerful Approach to Multiple Testing. Royal Statistical Society Journal Series B: Methodological. 1995;57(1):289–300. doi:10.1111/j.2517-6161.1995.tb02031.x

34. Lacalle-Aurioles M, Iturria-Medina Y. Fornix degeneration in risk factors of Alzheimer’s disease, possible trigger of cognitive decline. Cereb Circ Cogn Behav. 2023;4:100158. doi:10.1016/j.cccb.2023.100158

35. Sakaie K, Koenig K, Lerner A, et al. Multi-shell diffusion MRI of the fornix as a biomarker for cognition in Alzheimer’s disease. Magnetic Resonance Imaging. 2024;109:221–226. doi:10.1016/j.mri.2024.03.030

36. Arun N, Gaw N, Singh P, et al. Assessing the Trustworthiness of Saliency Maps for Localizing Abnormalities in Medical Imaging. Radiol Artif Intell. 2021;3(6):e200267. doi:10.1148/ryai.2021200267

