## Supplementary Materials for "Testing the explainers: simulation-validated attribution maps of brain age in normal aging and Alzheimer’s disease"

### A. Simulation Patterns

**Supplementary Table S1. Brain regions removed in Patterns I–III.** Patterns IV–VI remove 1, 2 and 5 mm boxes within the Pattern III regions.

| **Pattern I** | **Pattern II** | **Pattern III** |
| --- | --- | --- |
| Right Hippocampus Left Hippocampus  Right entorhinal area  Left entorhinal area | Right Hippocampus Left Hippocampus  Right entorhinal area  Left entorhinal area  temporal lobe WM right  temporal lobe WM left  Right angular gyrus  Left angular gyrus  Right medial frontal cortex  Left medial frontal cortex  Right posterior cingulate gyrus  Left posterior cingulate gyrus  Right Inf Lat Vent  Left Inf Lat Vent  Right Lateral Ventricle  Left Lateral Ventricle | Right Hippocampus Left Hippocampus  Right entorhinal area  Left entorhinal area  temporal lobe WM right  temporal lobe WM left  Right angular gyrus  Left angular gyrus  Right medial frontal cortex  Left medial frontal cortex  Right posterior cingulate gyrus  Left posterior cingulate gyrus  Right Inf Lat Vent  Left Inf Lat Vent  Right Lateral Ventricle  Left Lateral Ventricle  Right Thalamus Proper Left Thalamus Proper  frontal lobe WM right  frontal lobe WM left  occipital lobe WM right  occipital lobe WM left  parietal lobe WM right  parietal lobe WM left |

The checkerboard Patterns IV, V and VI were applied within the 24 Pattern III regions. Ground-truth fractions of brain voxels (voxels non-zero in at least half of 50 cognitively normal volumes): Pattern I 0.88%, II 11.55%, III 37.55%, IV 0.03%, V 0.17%, VI 1.42%.

### B. Model Architecture

**B.1 Overview**

Brain age was predicted with a three-dimensional adaptation of EfficientNet-B1, implemented via the MONAI EfficientNetBN class. EfficientNet applies *compound scaling*, in which network depth, width, and input resolution are scaled jointly by a single coefficient *φ* rather than independently, under the constraint that total FLOPs scale as approximately $2^{\varphi}$. Relative to the B0 baseline, B1 corresponds to a depth coefficient of 1.1 and a width coefficient of 1.0, so the variant deepens the network without widening its feature maps, a favorable trade-off for volumetric data, where channel width dominates memory consumption.

**B.2 Adaptation to volumetric input**

All two-dimensional operations in the reference architecture were replaced by their three-dimensional counterparts: Conv2d → Conv3d, BatchNorm2d → BatchNorm3d, and 2D adaptive average pooling → 3D. The network accepts a single-channel input of shape $1\times170\times208\times159$, for the simulation volumes (1 × 170 × 208 × 160 for the real-data model), corresponding to one *z*-scored RAVENS volume.

**B.3 Backbone structure**

The backbone consists of a strided stem convolution, a sequence of mobile inverted bottleneck convolution (MBConv) stages, and a head convolution. Each MBConv block comprises:

1. a pointwise $1\times1\times1$ expansion convolution raising the channel count by the expansion ratio;
2. a depthwise $k\times k\times k$ convolution ($k\in\left\{ 3,5 \right\}$) applying one filter per channel;
3. a squeeze-and-excitation module that global-average-pools the feature map, passes it through a two-layer bottleneck, and rescales each channel by the resulting gate;
4. a pointwise $1\times1\times1$ projection convolution returning to the output channel count.

Residual connections are applied where input and output shapes match. Activation throughout is the Swish (SiLU) function, $f\left( x \right)=x\cdot\sigma\left( x \right)$, with batch normalization after each convolution.

| Stage | Operator | Kernel | Stride | Output channels | Repeats (B1) |
| --- | --- | --- | --- | --- | --- |
| Stem | Conv3d | 3³ | 2 | 32 | 1 |
| 1 | MBConv1 | 3³ | 1 | 16 | 2 |
| 2 | MBConv6 | 3³ | 2 | 24 | 3 |
| 3 | MBConv6 | 5³ | 2 | 40 | 3 |
| 4 | MBConv6 | 3³ | 2 | 80 | 4 |
| 5 | MBConv6 | 5³ | 1 | 112 | 4 |
| 6 | MBConv6 | 5³ | 2 | 192 | 5 |
| 7 | MBConv6 | 3³ | 1 | 320 | 2 |
| Head | Conv3d | 1³ | 1 | 1280 | 1 |

Repeat counts follow the B1 depth coefficient, $\left\lceil1.1\times r_{B0} \right\rceil$, giving 23 MBConv blocks in total. The subscript on MBConv denotes the expansion ratio.

**B.4 Regression head**

The head convolution output is reduced by global average pooling over all three spatial dimensions to a 1280-dimensional vector, followed by dropout and a single fully connected layer with one output unit producing the predicted age in years. No output activation is applied, and the model is trained directly against chronological age under a mean squared error objective (AdamW optimizer). Dropout is the rate built into the MONAI B1 configuration (0.2); the dropout_prob argument exposed by our model constructor is retained for interface consistency with the other architectures in the codebase and does not override this value.

**B.5 Capacity**

The model contains 7,447,777 (≈7.45 million) trainable parameters. Training used automatic mixed precision with a batch size of 6 for the real-data model (4 for the simulation models) on a single NVIDIA Tesla V100S (32 GB).

**B.6 Target layer for attribution**

GradCAM and Guided GradCAM require a designated convolutional layer from which feature maps and gradients are extracted. Attributions were computed at efficientnet._blocks.6 (the last MBConv stage, stage 7 in the table above: two blocks with 320 output channels, immediately preceding the 1 × 1 × 1 head convolution), with the resulting coarse activation map trilinearly interpolated to the full input resolution.

### C. Supplementary Results

**Supplementary Table S2. Brain age gap by diagnostic group.** Age-bias-corrected brain age gap (years) by group, and each patient group versus CN from a linear model adjusted for age, sex and cohort, overall and within each cohort.

| **Group** | ***n*** | **Gap, mean (SD)** | **Difference vs CN (95% CI)** | ***P* (Holm)** | **ADNI: difference (95% CI)** | **Knight ADRC: difference**  **(95% CI)** |
| --- | --- | --- | --- | --- | --- | --- |
| CN | 1078 | 0.00 (3.71) | reference |  | reference | reference |
| EMCI | 176 | 1.34 (3.43) | 1.29 (0.59 to 1.99) | < 0.001 | 1.43 (0.70 to 2.16) | — |
| LMCI | 157 | 1.94 (3.40) | 1.95 (1.23 to 2.67) | < 0.001 | 2.09 (1.34 to 2.84) | — |
| AD | 299 | 3.28 (3.51) | 3.31 (2.82 to 3.80) | < 0.001 | 3.69 (2.92 to 4.45) | 3.04 (2.39 to 3.68) |

The bias model, *gap* = 28.65 − 0.414 × *age*, was fitted in CN participants and subtracted from every participant. Group effect: F(3, 1703) = 58.8, *P* < 0.001; sex, *P* = 0.008; age, *P* = 0.004; cohort, *P* = 0.97. Within-cohort models are adjusted for age and sex; the Knight ADRC has no EMCI or LMCI participants (ADNI, CN *n* = 182; Knight ADRC, CN *n* = 896, AD *n* = 152). AD combines ADNI AD (*n* = 147) and Knight ADRC AD dementia (*n* = 152).

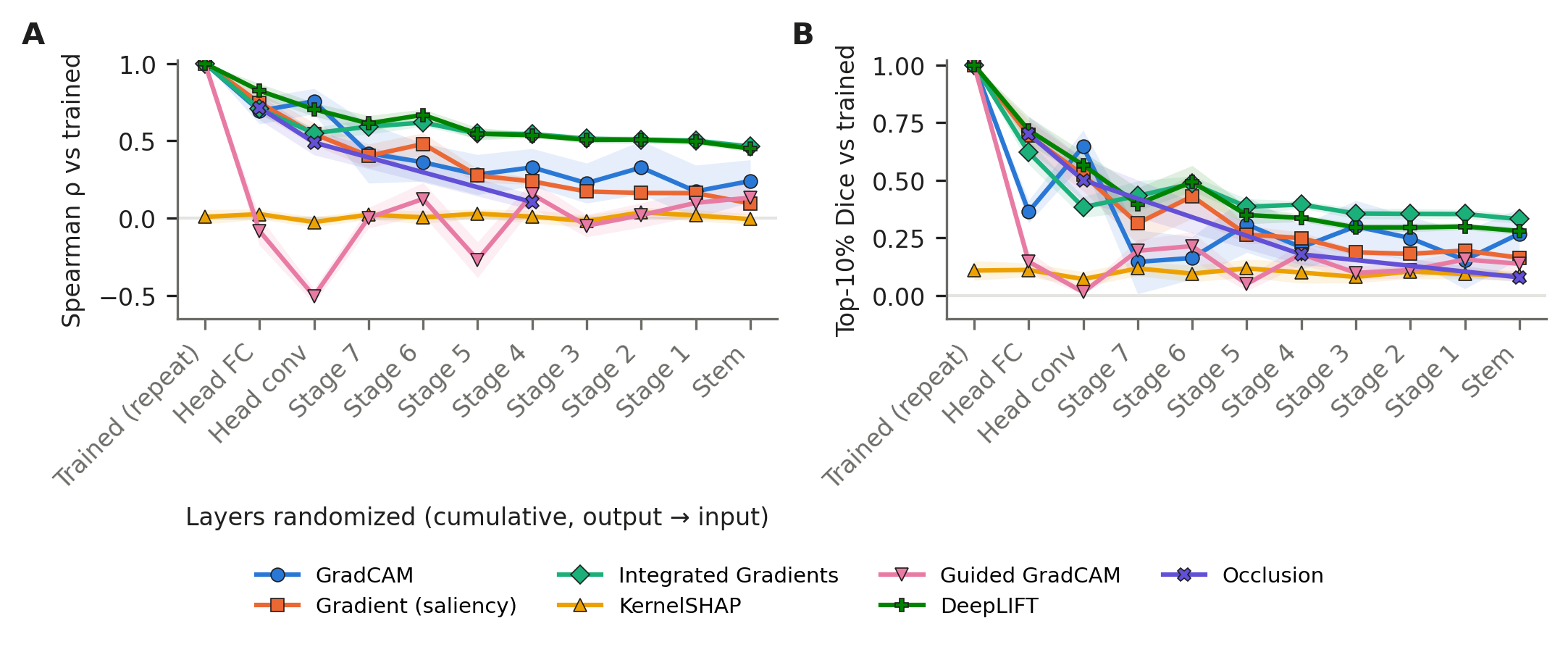

**Supplementary Figure S1. Model-randomization sanity check on the real-data model.** (A) Spearman rank correlation over brain voxels and (B) Dice overlap of the top 10% of brain voxels between each method’s map from the trained model and from models whose weights were re-initialized cumulatively from the regression head (left) to the input stem (right); mean ± SD over 40 held-out participants of fold 0 (20 CN, 20 PT; occlusion, 4 participants at four steps). The first point is the test-retest similarity of two runs on the trained model with different random seeds, which is 1 for deterministic methods. In (A), the occlusion curve ends at stage 4 because the fully randomized model’s output no longer depends on the input, so its occlusion map is flat.

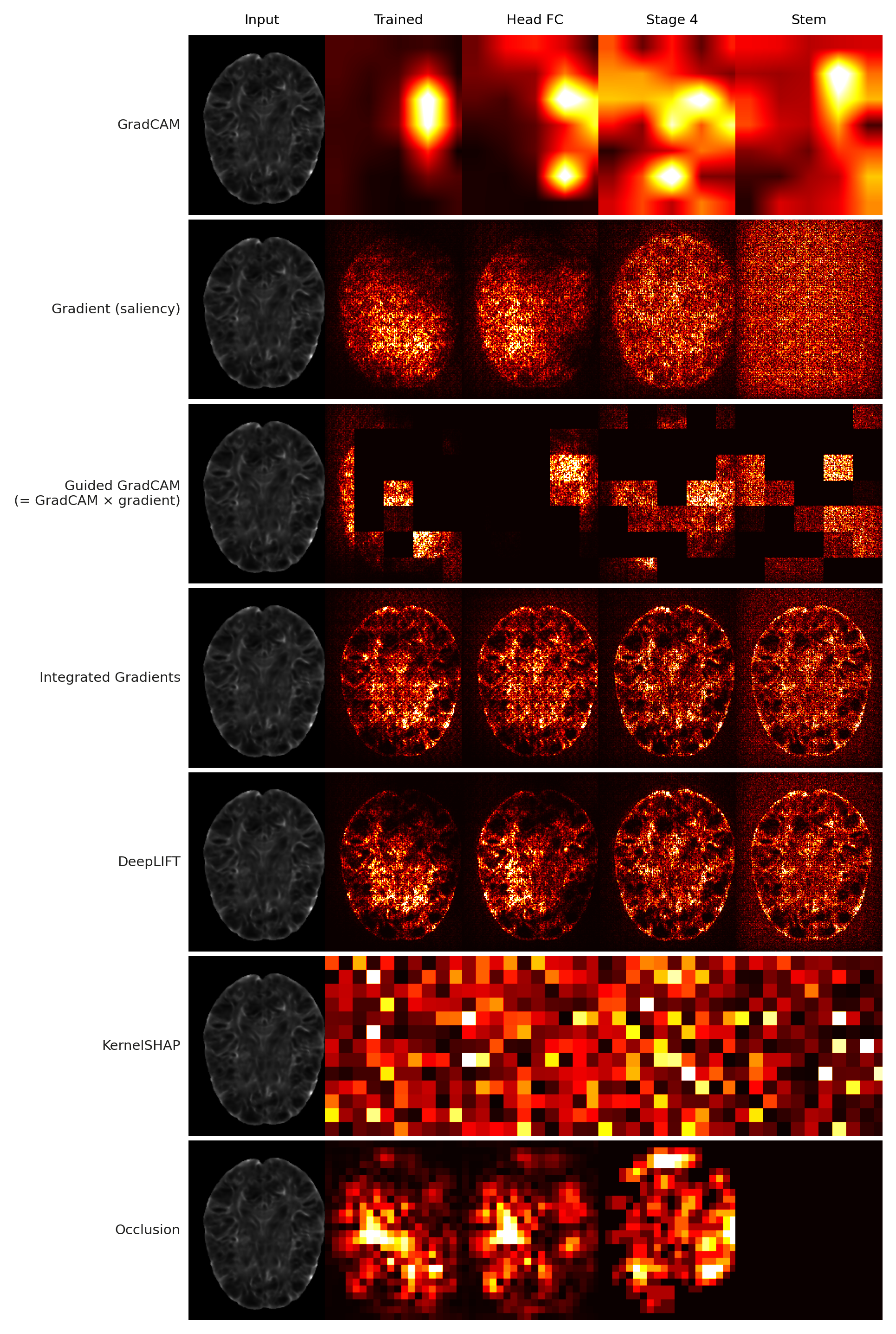

**Supplementary Figure S2. Example attribution maps under model randomization.** One held-out participant’s axial attribution slice for each method at four steps of the cascade in Supplementary Figure S1: trained model, regression head re-initialized, all layers down to stage 4 re-initialized, and all layers re-initialized; the left column shows the input. Each panel is scaled to its own 99th percentile. Integrated Gradients and DeepLIFT still trace the brain outline and sulci of the input after full randomization, whereas the gradient (saliency) map becomes unstructured; the occlusion map of the fully randomized model is flat.

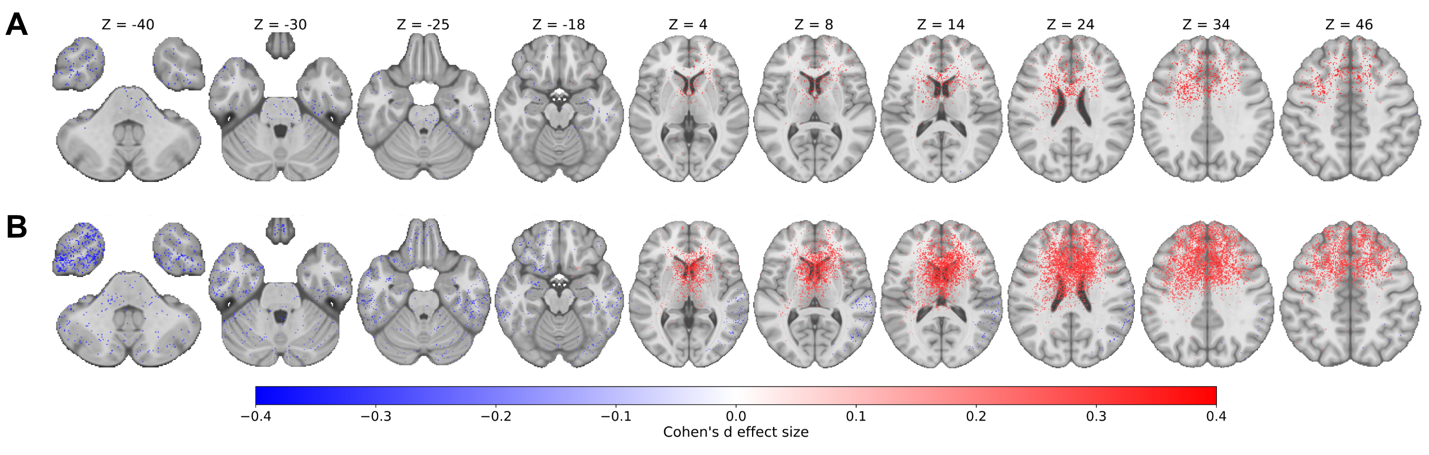

**Supplementary Figure S3. Attribution differences within each cohort.** Voxel-wise Cohen’s d for CN versus patients from a linear model adjusted for age and sex, fitted separately in (A) ADNI (CN, *n* = 182; PT, *n* = 480) and (B) the Knight ADRC (CN, *n* = 896; AD, *n* = 152). Only voxels surviving FDR correction (*q* < 0.05) are colored; red, higher attribution in CN; blue, higher attribution in patients. The color scale is the same as in Figure 4.
